# Deep Learning-Based Segmentation of Temporal Bone Structures from Computed Tomography for Otologic Surgical Planning: An Ex Vivo Study with Clinical Usability Evaluation

**DOI:** 10.64898/2026.12.23.26371320

**Authors:** Jere J. Järvenpää, Jussi Tohka, Tomi Timonen, Aarno Dietz, Matti Iso-Mustajärvi, Petri Tanska

**Author notes:** Equal contribution (Matti Iso-Mustajärvi, Petri Tanska). Corresponding author: Jere J. Järvenpää, M.Sc. (Tech), Department of Technical Physics, University of Eastern Finland, POB 1627, FI-70211 Kuopio, Finland; Science Service Centre, Kuopio University Hospital, POB 100, FI-70029 Kuopio, Finland.

## Abstract

**Purpose:** Manual segmentation of complex temporal bone anatomy is time-consuming but can support otologic surgery planning. This study aimed to develop and evaluate a deep learning model for automatic segmentation of surgically relevant temporal bone structures from computed tomography (CT) and assess its suitability for surgery planning and training.

**Methods:** A model based on the self-configuring nnU-Net framework was trained on 91 manually segmented ex vivo temporal bone cone-beam CT (CBCT) volumes. Independent testing used 11 manually segmented volumes acquired with conventional high-resolution CT and CBCT scanners not used in model training. Five ear, nose and throat (ENT) specialists assessed anatomical correctness, usability for planning and training in a simulated preoperative setting using a five-point Likert-scale questionnaire.

**Results:** Independent test results (Dice similarity coefficient [Dice], 95th percentile Hausdorff distance [HD95, mm], and average symmetric surface distance [ASSD, mm], respectively) were 0.90/0.37/0.11 for the inner ear, 0.65/2.68/0.42 for the facial nerve, 0.80/2.45/0.62 for the external auditory canal, 0.60/1.57/0.27 for the sigmoid sinus, and 0.57/5.90/1.24 for the dura of the middle cranial fossa. ENT specialists evaluated three segmentations with near-median performance (mean Dice scores: 0.73, 0.73, and 0.72), assigning mean ratings of 4.5 for anatomical correctness, 4.0 for clinician-reviewed preoperative planning, and 4.8 for otologic surgery training.

**Conclusion:** The model segmented target structures in CT scans not used in training, although performance varied by structure and dataset. Surgeon assessments support its potential use in clinician-reviewed preoperative planning and otologic surgical training, although further in vivo validation is required before routine clinical use.

## INTRODUCTION

Temporal bone surgery involves operating within an anatomically complex region characterized by densely packed neurovascular structures and substantial inter-individual variability [1]. These procedures demand surgical experience, comprehensive three-dimensional (3-D) anatomical understanding and extensive hands-on training [2]. One such procedure is cochlear implantation, an effective treatment for individuals with severe-to-profound sensorineural hearing loss [3], which requires careful consideration of several critical structures within the temporal bone.

Preoperative computed tomography (CT) imaging provides detailed information on individual temporal bone anatomy and facilitates the identification of anatomical landmarks during temporal bone surgery [1, 4, 5]. However, students, residents and novice surgeons often experience difficulties in translating two-dimensional (2-D) CT image information into a reliable 3-D mental representation [1, 4]. In many settings, preoperative planning therefore remains largely based on manual interpretation of 2-D CT images, which may impose a substantial cognitive burden and reduce consistency and efficiency [5].

Segmentation of anatomical structures in CT image stacks allows the generation of 3-D visualizations of anatomical structures and thus can support preoperative planning by explicitly identifying the position and shape of structures at risk before the surgical approach is defined [6]. In temporal bone surgery, structures at risk include the facial nerve, inner ear (cochlea, vestibule, and semicircular canals), external auditory canal, sigmoid sinus, and the dura of the middle cranial fossa (dura). These structures are confined within a narrow surgical corridor and require refined surgical drilling for safe exposure, making their identification and preservation challenging. Among these, the facial nerve is particularly important because it often lies close to the optimal surgical pathway to the inner ear and exhibits considerable anatomical variability [4]. Facial nerve injury causes facial paralysis, which results in significant morbidity and impairs the patient’s quality of life. Furthermore, the small size of these structures and their limited contrast in CT imaging complicate their detection and accurate delineation. Manual segmentation is therefore time-consuming [4, 7, 8] and operator-dependent, with variability arising from differences in individual segmentation strategies, accuracy criteria, and software tools. Although automated methods have been proposed, their integration into routine surgical workflows has been very limited.

Recently, several methods based on deep learning, specifically convolutional neural networks (CNNs), have been proposed for automated segmentation of the temporal bone structures in CT or magnetic resonance imaging (Supplementary Material, Section A). Reported approaches include 2-D [7, 9–11] and 3-D U-Net variants [4, 12–20], hybrid CNN-transformer architectures such as UNETR [21, 22], and self-configuring segmentation frameworks such as nnU-Net [23]. Some studies focus on single structures (e.g., cochlea or the inner ear) [9–11, 13, 15, 18, 21], whereas others address multi-class segmentation involving several temporal bone structures [4, 7, 12, 14, 16, 17, 20, 22, 23]. Automated segmentation of temporal bone structures is challenging due to the small size of the anatomical structures relative to the spatial resolution of the images, as well as high anatomical variability [8, 19]. Nevertheless, high accuracy has frequently been reported for inner ear (or cochlea) segmentation, with Dice similarity coefficients (Dice) above 0.90 [4, 9–12, 14–17, 20–23]. Reported Dice values for other structures are more variable and include 0.68-0.86 for the facial nerve [4, 7, 12, 14, 16, 17, 20, 22, 23], 0.61-0.90 for the external auditory canal [7, 12, 20, 23], 0.86 for the sigmoid sinus [4, 20], and 0.80 for the combined sigmoid sinus and dura [23]. However, differences in the structures included, anatomical segmentation protocols, and label definitions limit direct comparison between studies.

Despite encouraging progress, validation strategies in prior studies remain heterogeneous, and no standardized validation approach exists. Many studies rely on validation or hold-out test sets from the same cohort (single source population) [4, 7, 9–12, 14, 15, 17, 19–23], whereas fewer evaluate performance on independent datasets acquired outside the development domain [13, 18]. This is an important limitation because segmentation performance may be sensitive to scanner type, acquisition protocol, voxel size, and anatomical variation. Validation within the development domain may provide overly optimistic performance estimates and does not establish robustness to unfamiliar acquisition conditions or image artifacts [24, 25]. Independent testing is therefore important when assessing the potential of automated segmentation for broader applications, including cochlear implantation planning, surgical education, or clinical decision support.

Quantitative segmentation metrics alone do not fully capture the practical suitability for surgical planning and training [18]. Segmentations should also be anatomically plausible, robust to variation in image quality, interpretable to surgeons, and compatible with efficient workflows. Surgeon assessment of anatomical correctness and perceived usability can therefore complement quantitative performance evaluation metrics of segmentations and derived 3-D visualizations.

In this study, we address two gaps in automated temporal bone segmentation: limited independent testing of multi-structure models across different CT scanners and acquisition modalities and limited qualitative assessment of segmentation results by clinical experts. We aim to develop an nnU-Net-based model for automatic segmentation of surgically relevant temporal bone structures, to evaluate its generalizability on an independent test set acquired with scanners not used in model training, and to assess its anatomical correctness and perceived usability for clinician-reviewed preoperative planning and surgical training by ear, nose, and throat (ENT) surgeons.

## METHODS

### Imaging Data

The study workflow is illustrated in Figure 1. A total of 102 cadaveric temporal bone CT image stacks were collected from five datasets acquired using different imaging systems (Table 1). Three of the datasets, *ProMax* (Planmeca ProMax 3D Max, Planmeca Oy, Helsinki, Finland), *XFI* (Planmeca XFI, Planmeca Oy, Helsinki, Finland) and *Somatom* (Siemens SOMATOM Force, Siemens Healthcare GmbH, Erlangen, Germany) were collected in-house at Kuopio University Hospital (Kuopio, Finland) between 2019 and 2026. These specimens were obtained and used in accordance with institutional guidelines and ethical approvals (approval no: 9202/06.01.03.01/2013 from Valvira, National Supervisory Authority for Welfare and Health for in-house datasets). To minimize the risk of data leakage, each temporal bone was scanned only once. Two publicly available datasets were obtained from Stebani et al. [15] (*DynaCT* dataset, Siemens Axiom-Artis DynaCT fpVCT scanner, Siemens Healthcare GmbH, Erlangen, Germany) and Sieber et al. [26] (*Accuitomo* dataset, 3D Accuitomo 170 Digital scanner, J. Morita Mfg. Corp., Kyoto, Japan) to evaluate model generalizability across different CT scanners. Ethical approvals for the open-access datasets are described in the original publications [15, 26]. The original *Accuitomo* dataset contains CBCT scans of temporal bone specimens acquired both before and after specimen preparation and embedding in epoxy resin. Only the unembedded scans were included in this study, as they more closely correspond to the other ex vivo temporal bone datasets. In the cohort, the *Somatom* dataset represents a differing imaging modality, whereas the *Accuitomo* dataset exhibits higher image noise compared with the other datasets.

**Figure 1:**
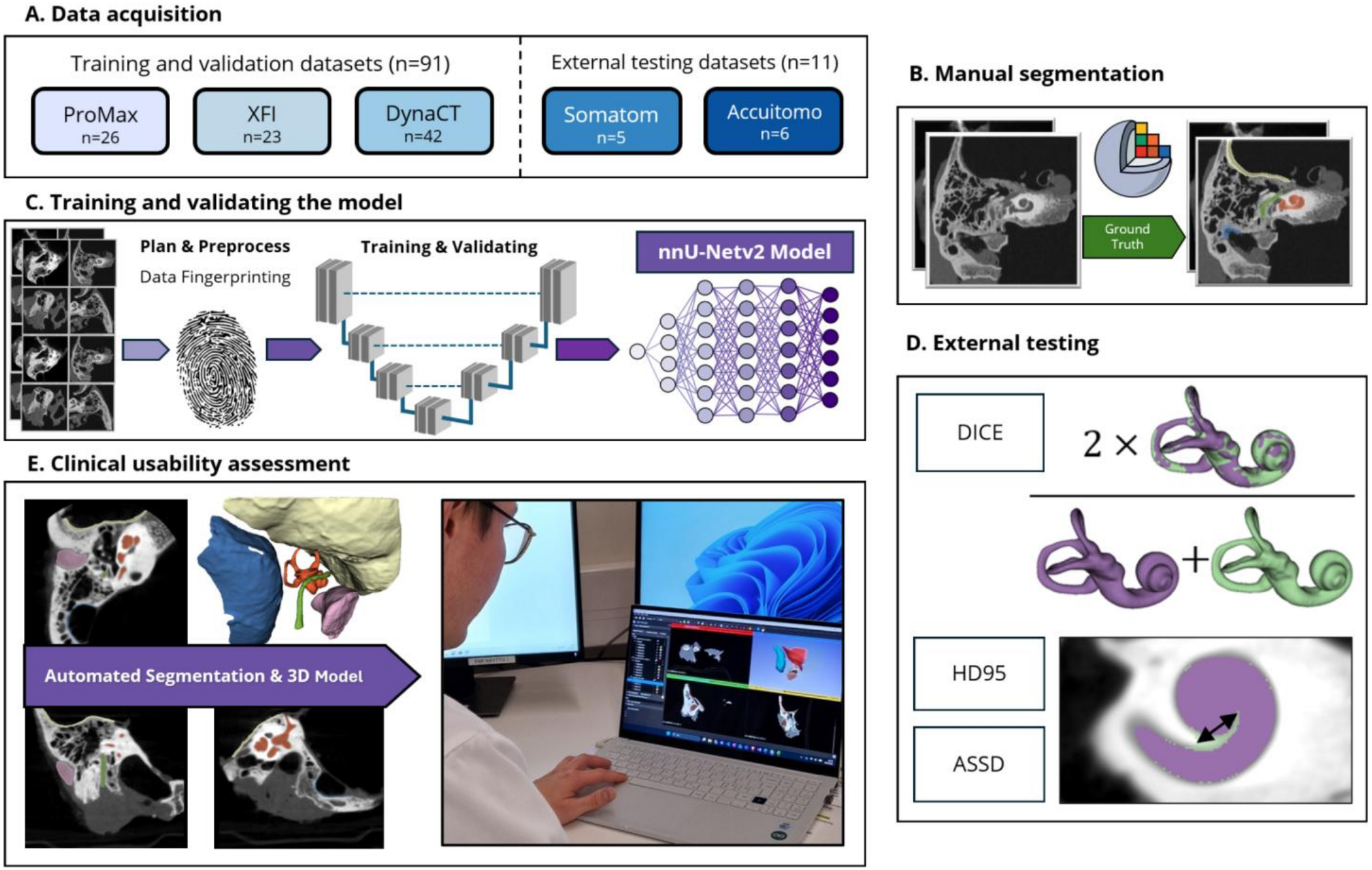
The workflow of automated segmentation of temporal bone structures in this study, presented in five steps. (**A**) The image acquisition of 102 ex-vivo temporal bones divided into five datasets by imaging device; Planmeca ProMax 3D Max, Planmeca XFI, Siemens Axiom-Artis DynaCT, Siemens SOMATOM Force and 3D Accuitomo 170 Digital. (**B**) Manual segmentation of semantic structures from *ProMax*, *XFI*, *DynaCT* and *Somatom* datasets and existing segmentations modified from *Accuitomo* dataset. (**C**) Training and validating the model with self-configuring framework of nnUNet. (**D**) External testing of the model on an independent test set. (**E**) Clinical usability assessment of segmentation in simulated preoperative planning setting.

**Table 1:** Dataset composition and main acquisition characteristics. 91 temporal bones were used in the development dataset (training & validation) and 11 for independent test set (external testing).

| Dataset | Temporal bones (n) | Modality | Voxel size (µm) | Usage | Source |
|---|---|---|---|---|---|
| ProMax | 26 | CBCT | 100 | Training & validation | In-house |
| XFI | 23 | CBCT | 300 | Training & validation | In-house |
| DynaCT | 42 | CBCT | 99 | Training & validation | Open access |
| Somatom | 5 | CT | 230 | External testing | In-house |
| Accuitomo | 6 | CBCT | 125 | External testing | Open access |

### Imaging Protocols

The *ProMax* scans were acquired using CBCT with a tube voltage of 80 kV, tube current of 16 mA, acquisition time of 15 s, field of view (FOV) of 50 × 50 × 55 mm^3^, and an isotropic voxel size of 100 µm. *XFI* images were acquired at 95 kV and 50 mA with a 4 s acquisition time, an FOV of 82 × 82 × 90 mm^3^, and a voxel size of 300 µm. *DynaCT* images were obtained at 109 kV and 21 mA with a 20 s acquisition time, an FOV of 51 × 51 × 41 mm^3^, and a voxel size of 99 µm [15]. *Somatom* scans were acquired at 100 kV and 94 mA with a 10 s acquisition time, an FOV of 117 × 117 × 86 mm^3^, and a voxel size of 230 µm. *Accuitomo* images had an FOV of 79 × 77 × 84 mm^3^ and a voxel size of 125 µm; the remaining acquisition parameters were not reported [26].

### Inclusion and Exclusion Criteria

Specimen inclusion was based on availability and fulfilment of predefined imaging and anatomical criteria. CT image stacks were included if the facial nerve, inner ear, external auditory canal, sigmoid sinus, and dura were clearly identifiable. As all data were obtained from cadaveric specimens, image stacks with major structural damage caused by dissection were excluded. Minor defects (e.g., saw cuts affecting the dura and/or sigmoid sinus) were accepted. One specimen (ID 17) from the *DynaCT* dataset was excluded due to the absence of the sigmoid sinus. From the *Accuitomo* dataset, only unembedded specimen images were included (specimen IDs: delta, epsilon, eta, gamma, theta and zeta). After applying these criteria, 102 CT image stacks were included in this study: *ProMax* (n = 26), *XFI* (n = 23), *DynaCT* (n = 42), *Somatom* (n = 5), and *Accuitomo* (n = 6).

### Manual Segmentation

In this study, manual segmentations were generated from scratch for the *ProMax*, *XFI*, *DynaCT* and *Somatom* datasets, whereas the existing annotations of the *Accuitomo* dataset were reviewed and refined. All segmentation and refinement were performed using 3D Slicer [27] (version 5.8.1), a free and open-source software platform for medical image visualization, processing, segmentation, and analysis.

To promote consistency across the datasets, all segmentations underwent a two-annotator review process. For the *ProMax*, *XFI* and *DynaCT* datasets, the initial annotations were generated by JJJ and subsequently reviewed by MI-M. For the *Somatom* dataset, the roles were reversed, with MI-M generating the labels and JJJ reviewing them. The existing annotations of the *Accuitomo* dataset were reviewed and refined by JJJ, followed by a second review by MI-M. Any necessary modifications were discussed and agreed upon by both annotators to establish the final ground truth labels.

The anatomical boundaries for manual segmentation were defined separately for each structure. The facial nerve was segmented based on its bony canal in the mastoid segment inferior to the lateral semicircular canal, as this segment is most relevant to mastoidectomy during cochlear implantation. The inner ear was segmented as a single volume including the cochlea, vestibule, and semicircular canals, extending to the boundary of the bony labyrinth. The bony portion of the external auditory canal was segmented from its lateral opening to the tympanic membrane (included), with boundaries defined at the bone–soft tissue interface. For the sigmoid sinus, only the bone–soft tissue interface was segmented because the vascular lumen is not preserved in cadaveric specimens. In this context, interface segmentation refers to the segmentation of a one- to three-voxel-thick layer, ensuring that the interface remains continuous and free of gaps. The dura was segmented along the bone–soft tissue interface.

For the *Accuitomo* dataset, the segmentations included in the dataset were modified in 3D Slicer to match the annotation protocol used for the other datasets. This included merging the inner ear structures into a single label and removing the portion of the facial nerve superior to the lateral semicircular canal. The original dura and sigmoid sinus segmentations were not used, as they included the adjacent soft tissue, whereas our annotation protocol defined these structures only at the bone–soft tissue interface, without including the soft tissue itself. Therefore, the dura and sigmoid sinus were re-segmented in all image stacks according to our annotation protocol. In one image stack, the facial nerve, which was missing from the original annotations, was segmented.

### Deep Learning Model Architecture, Training, Model Selection and Evaluation Metrics

We used the self-configuring nnU-Net v2 framework (version 2.8.1), which adapts data preprocessing, network architecture, training, and post-processing to the characteristics of the input dataset [28]. The framework was run in Python (version 3.12) using PyTorch (version 2.13.0) and CUDA (version 13.0). Based on a dataset fingerprint describing image dimensions, voxel spacing, and intensity distributions, nnU-Net automatically determines preprocessing parameters, including target voxel spacing and intensity normalization, as well as patch size, batch size, and network topology, while accounting for a predefined GPU memory budget. This reduces the need for hyperparameter optimization. We employed the residual encoder U-Net architecture, which incorporates residual blocks in the encoder and skip connections between the encoder and decoder to facilitate multi-scale feature learning [29].

The development dataset (n = 91) was used for model training, internal validation, and model selection. Two residual encoder presets, medium (M) and large (L), were selected based on the findings of Isensee et al. [28], as they offered the highest segmentation performance within reasonable computational time and resource requirements. For both presets, we followed the standard nnU-Net v2 protocol, in which four network configurations are trained and the best-performing configuration or ensemble is subsequently selected based on cross-validation performance [28]: 2D, 3D full-resolution, 3D low-resolution, and 3D full-resolution cascade.

Model training and internal validation were performed using five-fold cross-validation within the development dataset. The dataset was divided into five approximately equal subsets. For each configuration, five separate models were trained, each using four subsets (approximately 80% of the development dataset) for training and the remaining subset (approximately 20%) for validation. Each case was thus used for training in four folds and for validation in one fold. Validation predictions were generated using the corresponding fold-specific model, which had not been trained on the respective validation subset.

Each model was trained for 1000 epochs with 250 training iterations per epoch. The loss function was the sum of soft Dice loss and cross-entropy loss, applied with deep supervision. Network parameters were optimized using stochastic gradient descent (SGD) with Nesterov momentum of 0.99, a weight decay of 3 × 10^-5^, and an initial learning rate of 0.01. The learning rate was progressively reduced throughout training using a polynomial learning rate scheduler. Training was performed on the Finnish national supercomputer Roihu (CSC – IT Center for Science, Espoo, Finland), using 16 ARM CPU cores, 120 GiB of CPU memory (RAM), and a single NVIDIA GH200 Grace Hopper superchip with 96 GiB of GPU memory.

Following cross-validation, the out-of-fold validation predictions from all five folds were aggregated separately for each configuration. Individual configurations and pairwise ensembles of different configurations were subsequently evaluated and compared using nnU-Net’s automated model selection procedure, based on the mean Dice across the five anatomical structures. The best-performing ensemble consisted of the 3D low-resolution configurations of the M and L residual encoder presets. Both presets employed an identical residual encoder U-Net architecture, differing only in their target isotropic voxel spacing (M: 0.264 mm; L: 0.175 mm) and patch size (M: 128 × 128 × 128 voxels; L: 192 × 192 × 192 voxels). A batch size of two was used for both configurations. Training these configurations took approximately 5 h (M) and 15 h (L) per fold, corresponding to approximately 100 GPU hours in total. Post-processing based on connected-component analysis was automatically selected by nnU-Net using validation predictions [28].

Internal validation was performed using a custom in-house Python pipeline (Python version 3.12), with evaluation metrics computed using MONAI (version 1.6.0), by comparing out-of-fold predictions with manual ground-truth segmentations using the Dice similarity coefficient (Dice), 95th percentile Hausdorff distance (HD95), and average symmetric surface distance (ASSD). Evaluation metrics were calculated separately for each anatomical structure from the pooled out-of-fold predictions and summarized across all cases (n = 91) as mean ± standard deviation (SD), calculated as the population standard deviation. Dice quantifies volumetric overlap between the predicted segmentation *S_P_* and ground truth *S_T_*, ranging from 0 (no overlap) to 1 (perfect overlap):

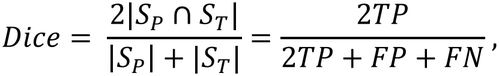

where TP, FP, and FN denote true positives (correctly segmented voxels), false positives (voxels in the predicted segmentation but not in the ground truth), and false negatives (voxels in the ground truth but not in the predicted segmentation), respectively [20, 24].

The Hausdorff distance quantifies the maximum boundary disagreement between two finite point sets *P* (predicted boundary points) and *T* (ground-truth boundary points):

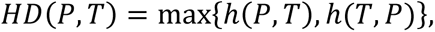

where

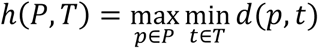

and *d* is the Euclidean distance [30]. HD95 replaces the maximum over directed distances with the 95th percentile, which limits the influence of possible outlier points:

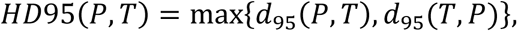

where

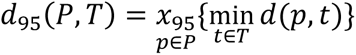

and *x*_95_ denotes the 95th percentile across the directed point-wise minimum distances [30]. HD95 provides a boundary-based displacement measurement, reported in millimeters (mm).

The ASSD is defined as [31, 32]:

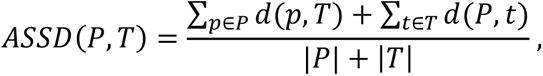

where

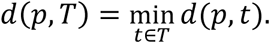

Smaller values (minimum value of 0 mm) for ASSD represent greater agreement between the predicted and the ground truth segmentation.

### External Testing

To evaluate model generalizability across different CT scanners and imaging modalities, external testing was performed on an independent test dataset comprising the Somatom and Accuitomo datasets (five and six scans, respectively). Inference was performed using the final ensemble, which comprised ten trained networks: five fold-specific networks from each of the 3D low-resolution configurations of the medium (M) and large (L) residual encoder presets. For each configuration, the network outputs were first averaged across the five fold-specific networks and converted to class probabilities, which were then averaged across the two configurations to obtain the final segmentation. The resulting segmentation was processed using the nnU-Net post-processing procedure selected during internal validation. The predicted segmentations were compared with the corresponding manual ground-truth segmentations using the same evaluation pipeline and performance metrics as in the internal validation. Additionally, specimen-specific performance was summarized as the mean Dice across the five anatomical structures. Both annotators visually inspected the external test-set predictions to characterize segmentation failure modes.

### Clinical Usability Assessment

Three specimens with overall Dice scores close to the median (0.72, 0.73, and 0.73) were selected from the independent test set. To include both test datasets, the two Somatom cases closest to the median and the Accuitomo case closest to the median were selected. Then, five ENT specialists, with a combined 37 years of surgical experience (mean 7.4 years), evaluated the three ex vivo temporal bone CT image stacks together with automatically generated segmentations of surgically relevant structures (facial nerve, inner ear, external auditory canal, sigmoid sinus, and dura), reflecting the standard preoperative planning setup at Kuopio University Hospital. The assessment was conducted using 3D Slicer, with the model-generated segmentations and corresponding 3-D reconstructions preloaded into the software, as illustrated in Figure 2. Each rater reviewed the CT image stacks in standard axial, coronal, and sagittal views and interacted with 3-D renderings of the segmented structures that could be freely rotated. The assessment was designed to simulate a clinician-reviewed preoperative planning setting. Raters evaluated three domains: anatomical correctness of the segmentations, usability for preoperative planning, and usability for otologic surgical training. Responses were given on a five-point Likert scale (1 = strongly disagree / not usable; 2 = disagree / major revisions needed; 3 = neutral / minor revisions needed; 4 = agree / minor edits acceptable; 5 = strongly agree / ready to use without modification). Raters were informed that automated segmentation required approximately one minute per volume on a standard laptop (Intel Core i7-10510U processor, integrated Intel UHD Graphics, 16 GB of DDR4 RAM, Microsoft Windows 11). The clinical usability assessment questionnaire is provided in Supplementary Material, Section B.

**Figure 2:**
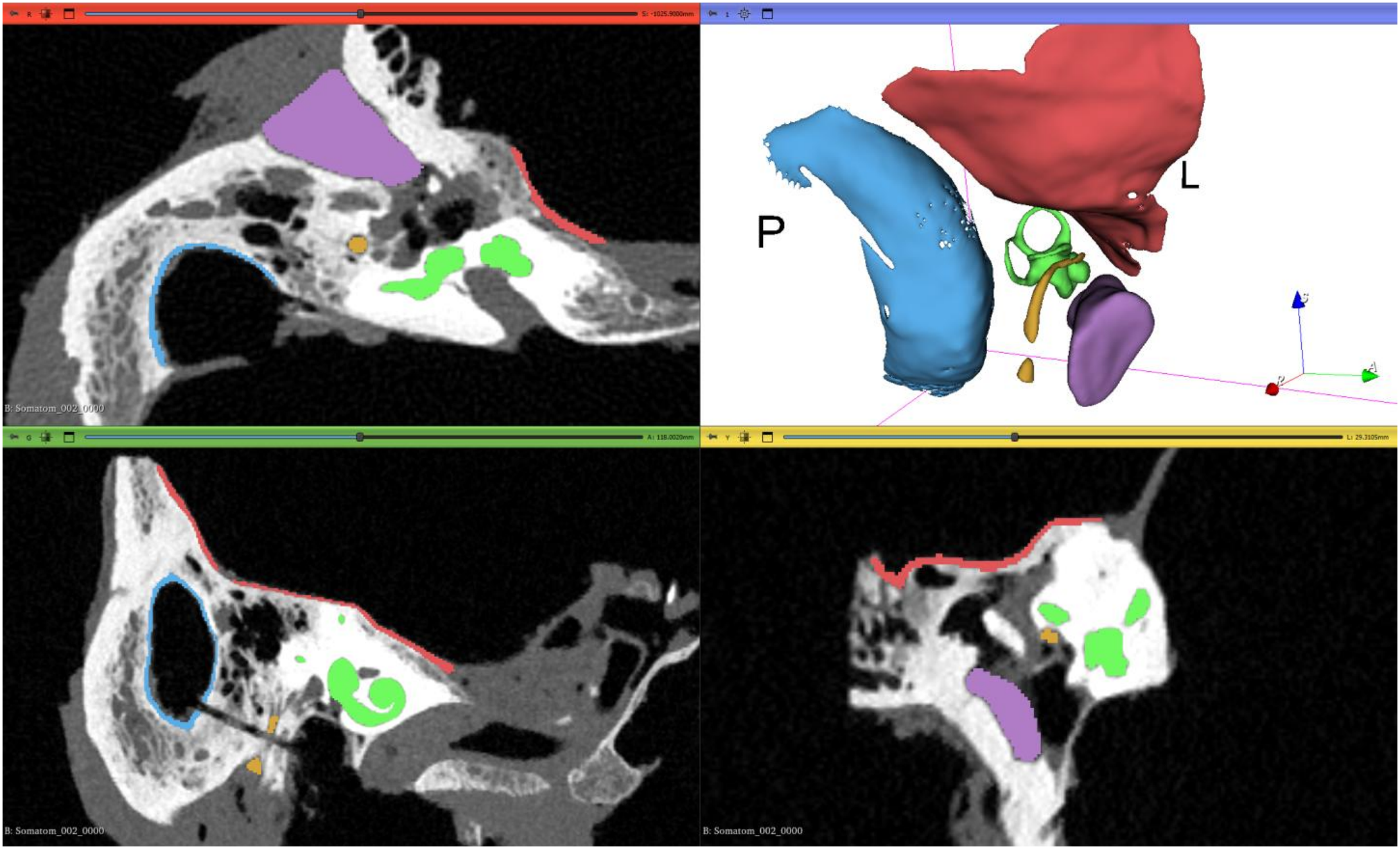
Automated segmentations of an ex vivo temporal bone used in the clinical usability assessment (3D Slicer view). The shown CT volume and corresponding segmentation represent the median-result case from the external testing cohort (Dice = 0.73). The axial (top left), coronal (bottom left), and sagittal (bottom right) sections, together with the 3D segmentation model (top right), were freely viewable. Structures are color-coded: inner ear (green), facial nerve (yellow), external auditory canal (purple), sigmoid sinus (blue) and dura of the middle cranial fossa (red).

## RESULTS

### Segmentation Performance in Development Dataset

The selected nnU-Net model generated segmentations of all five target structures (inner ear, facial nerve, external auditory canal, sigmoid sinus, and dura) in all but one case, in which the sigmoid sinus was not correctly identified. Quantitative performance metrics, calculated from the pooled out-of-fold predictions across all validation cases, are summarized in Table 2 as mean ± standard deviation.

**Table 2:** Five-fold cross-validation results of the selected model configuration, an ensemble of the 3D low-resolution configurations of the M and L residual encoder presets, on the development dataset (n = 91). Results are reported per anatomical structure as mean ± standard deviation (SD) for the Dice similarity coefficient (Dice), 95^th^ percentile Hausdorff distance (HD95) and average symmetric surface distance (ASSD).

| Anatomical structure | Dice ± SD ( - ) | HD95 ± SD (mm) | ASSD ± SD (mm) |
|---|---|---|---|
| Facial nerve | 0.85 ± 0.10 | 0.77 ± 0.99 | 0.14 ± 0.12 |
| Inner ear | 0.94 ± 0.05 | 0.20 ± 0.21 | 0.07 ± 0.06 |
| External auditory canal | 0.91 ± 0.08 | 1.35 ± 1.25 | 0.28 ± 0.29 |
| Sigmoid sinus | 0.77 ± 0.14 | 1.97 ± 3.52 | 0.40 ± 1.37 |
| Dura of middle cranial fossa | 0.77 ± 0.13 | 1.90 ± 3.58 | 0.31 ± 0.52 |

### Segmentation Performance in Independent Test Sets

On the independent test sets, the selected model generated segmentations for all target structures with anatomically plausible boundaries. Segmentation performance was highest for the inner ear (mean Dice 0.90 ± 0.04), demonstrating excellent agreement with the manual reference segmentations. The external auditory canal also showed high performance (mean Dice 0.80 ± 0.17), whereas the facial nerve achieved lower performance (mean Dice 0.65 ± 0.07), with inaccuracies primarily related to incomplete delineation of the full anatomical extent of the structure. The sigmoid sinus and dura achieved mean Dice scores of 0.60 ± 0.08 and 0.57 ± 0.15, respectively, representing the lowest segmentation performance among the evaluated structures. To assess generalizability across different imaging modalities, the results of conventional CT and CBCT are reported separately. Quantitative performance metrics are presented in Table 3.

**Table 3:** Segmentation performance on the independent test set, reported separately for conventional CT (*Somatom*) and CBCT (*Accuitomo*). Results are reported per anatomical structure as mean ± standard deviation (SD) for the Dice similarity coefficient (Dice), 95^th^ percentile Hausdorff distance (HD95) and average symmetric surface distance (ASSD).

| *Somatom* dataset, conventional CT (n = 5) |  |  |  |
| Anatomical structure | Dice ± SD ( - ) | HD95 ± SD (mm) | ASSD ± SD (mm) |
|---|---|---|---|
| Facial nerve | 0.67 ± 0.08 | 1.82 ± 1.21 | 0.36 ± 0.15 |
| Inner ear | 0.94 ± 0.02 | 0.29 ± 0.06 | 0.07 ± 0.02 |
| External auditory canal | 0.90 ± 0.03 | 1.03 ± 0.37 | 0.29 ± 0.09 |
| Sigmoid sinus | 0.57 ± 0.05 | 1.29 ± 0.51 | 0.25 ± 0.05 |
| Dura of middle cranial fossa | 0.65 ± 0.06 | 3.35 ± 3.06 | 0.44 ± 0.26 |
| *Accuitomo* dataset, CBCT (n = 6) |  |  |  |
| Anatomical structure | Dice ± SD ( - ) | HD95 ± SD (mm) | ASSD ± SD (mm) |
| Facial nerve | 0.64 ± 0.07 | 3.40 ± 1.11 | 0.48 ± 0.17 |
| Inner ear | 0.87 ± 0.02 | 0.44 ± 0.13 | 0.15 ± 0.02 |
| External auditory canal | 0.71 ± 0.18 | 3.63 ± 2.38 | 0.89 ± 0.80 |
| Sigmoid sinus | 0.63 ± 0.08 | 1.80 ± 1.88 | 0.29 ± 0.20 |
| Dura of middle cranial fossa | 0.51 ± 0.18 | 8.03 ± 6.07 | 1.91 ± 1.93 |

Comparison of segmentation performance and between-case variability across the development and independent test datasets is shown in Figure 3.

**Figure 3:**
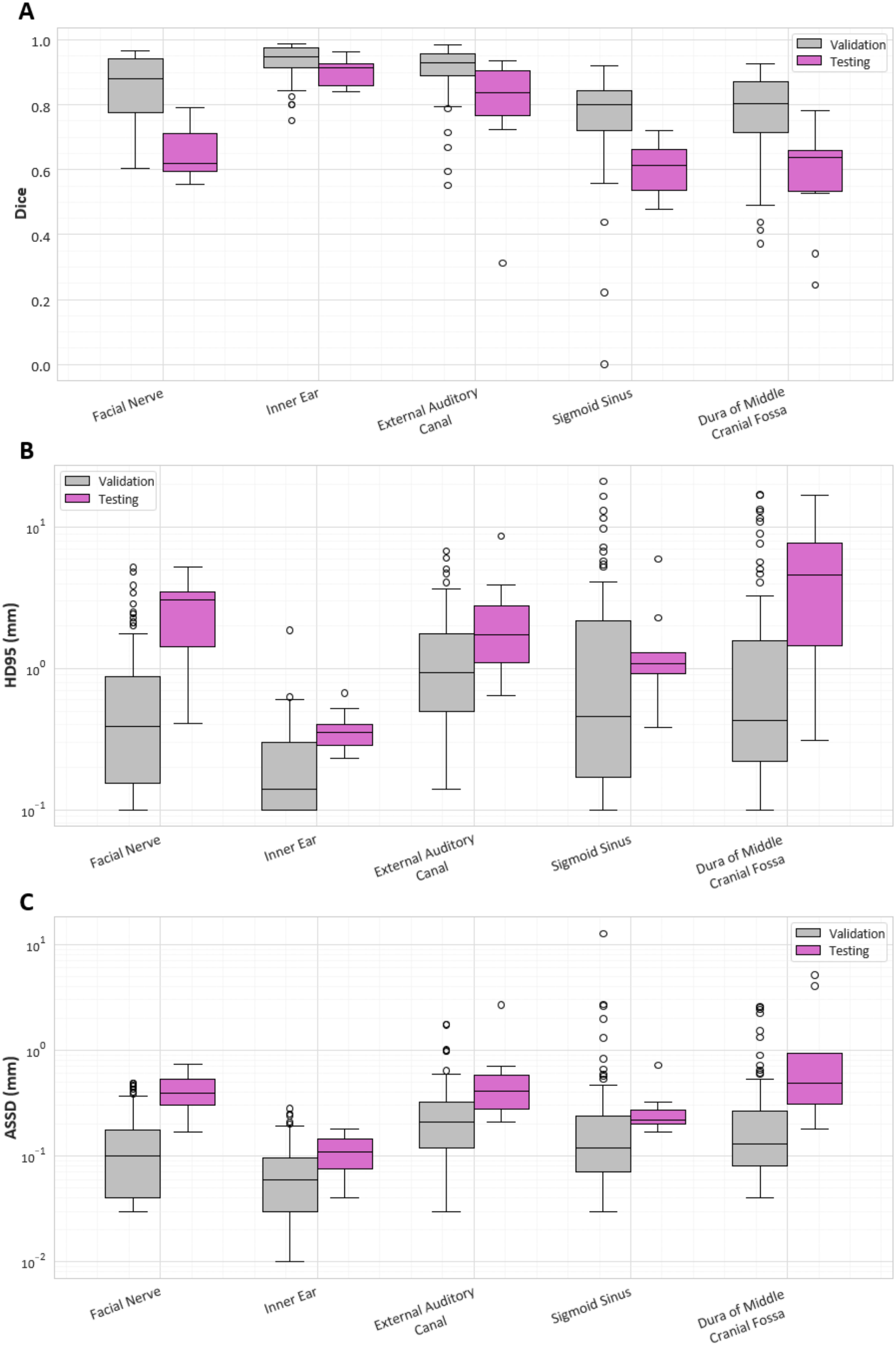
Boxplot distributions of (**A**) Dice similarity coefficient (Dice), (**B**) 95th percentile Hausdorff distance (HD95), and (**C**) average symmetric surface distance (ASSD) for each anatomical structure, comparing five-fold cross-validation (validation) and independent testing (testing). Points beyond 1.5 times the interquartile range are shown as outliers. Logarithmic scales are used for HD95 and ASSD.

### Failure Mode Analysis

Visual inspection of test-set predictions by the annotators (JJJ and MI-M) showed generally preserved anatomical continuity and smooth, anatomically consistent boundaries for high-contrast structures, particularly the inner ear and external auditory canal. Under-segmentation was the most common error in thin, lower-contrast structures, especially the sigmoid sinus and dura of the middle cranial fossa, with small and occasionally larger regions missed. Representative examples are shown in Figures 4 and 5. Figure 4 presents a median-performing case from the *Somatom* dataset with a mean Dice score of 0.73 across all segmented structures. The case is further evaluated as part of the clinical usability assessment. Figure 5 illustrates two cases from the *Accuitomo* dataset with poor segmentation performance and the largest boundary errors. In one Accuitomo case, the external auditory canal and dura were largely under-segmented (Dice 0.31 and 0.25, respectively), which explains the large variability for these structures in the independent test set. Overall, the largest boundary errors were observed in the *Accuitomo* dataset, which exhibited higher image noise than the training datasets.

**Figure 4:**
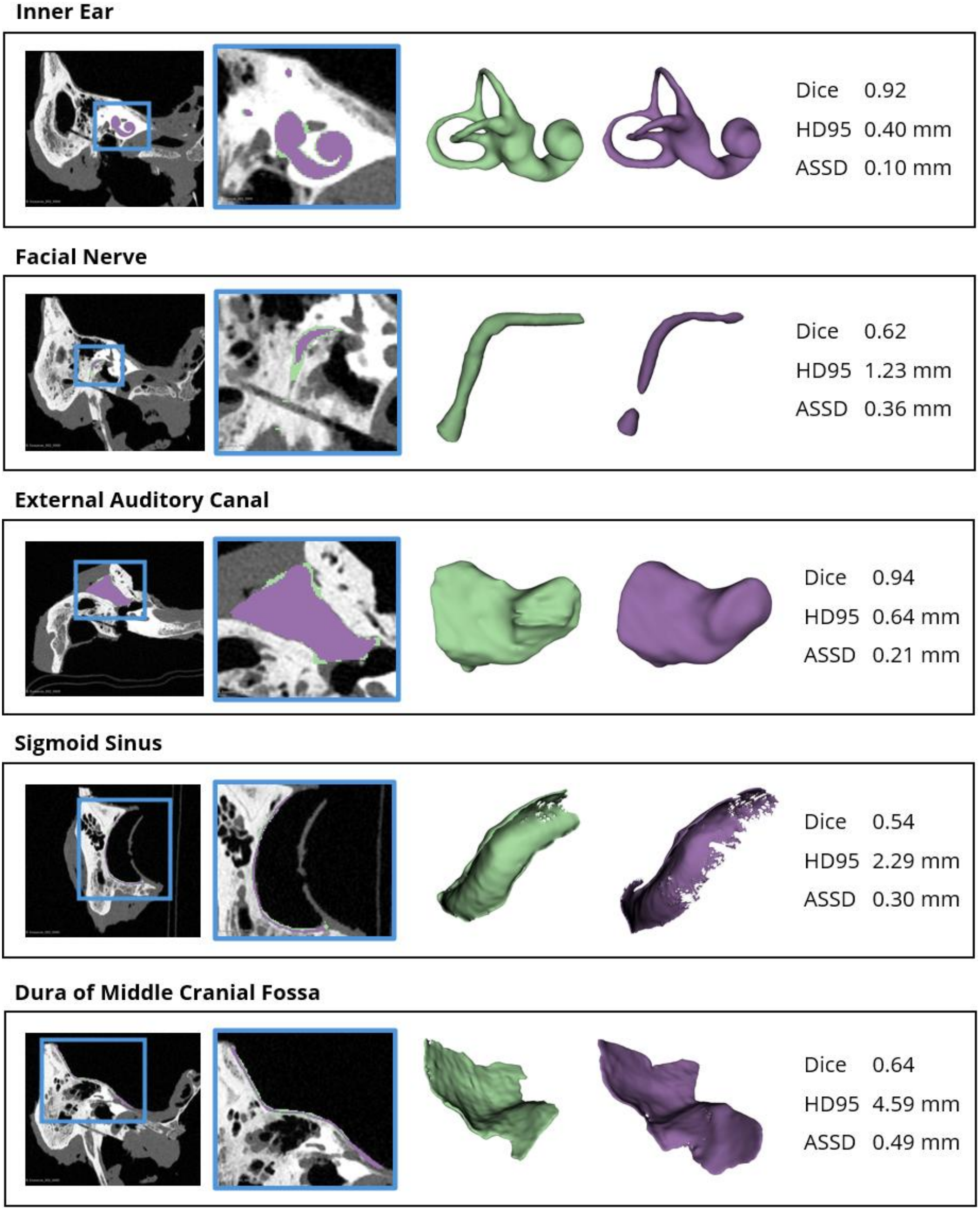
Visual comparison of ground-truth and predicted segmentations with quantitative performance metrics. The selected CT volume from the independent test set represents the median-performing case, with an overall mean Dice score of 0.73 across all segmented structures. From top to bottom, the anatomical structures shown are the inner ear, facial nerve, external auditory canal, sigmoid sinus, and dura of the middle cranial fossa. From left to right, the columns display the CT slice with ground-truth (green) and predicted (purple) segmentation overlays, a magnified view of the region indicated by the blue rectangle, the ground-truth segmentation, the predicted segmentation, and the corresponding quantitative performance metrics. A saw-cut line resulting from ex vivo temporal bone preparation is visible in the CT images.

**Figure 5:**
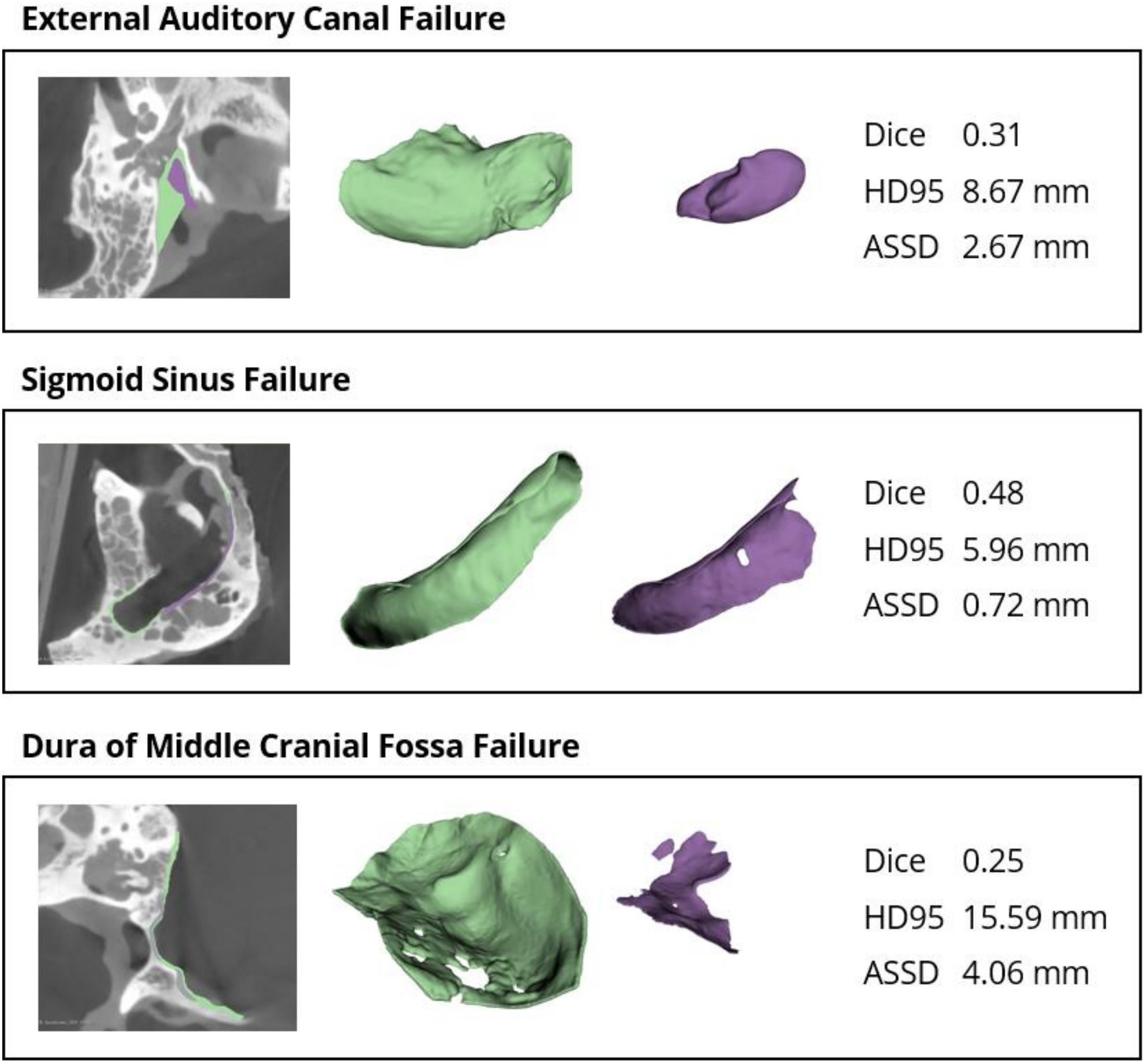
Representative examples of segmentation errors in the independent test set. The selected examples are from two CT volumes with the lowest overall Dice scores (0.69 and 0.55) in the test set, both belonging to the *Accuitomo* dataset. All CT volumes in the *Accuitomo* dataset exhibited visible image noise, as illustrated in the presented CT slices. From top to bottom, the anatomical structures are the external auditory canal, sigmoid sinus, and dura of the middle cranial fossa. From right to left, the panels show the CT slice with ground-truth (green) and predicted (purple) segmentation overlays; the ground-truth segmentation; the predicted segmentation; and quantitative segmentation performance metrics. In the case showing inaccurate segmentation of the external auditory canal, the canal was filled with material consistent with cerumen, which may have contributed to the segmentation error.

### Clinical Evaluation in a Preoperative Setting

The clinical evaluation considered anatomical plausibility, interpretability, and perceived usefulness for preoperative planning and/or training (Supplementary material section B). Summary results are provided in Table 4.

**Table 4:**
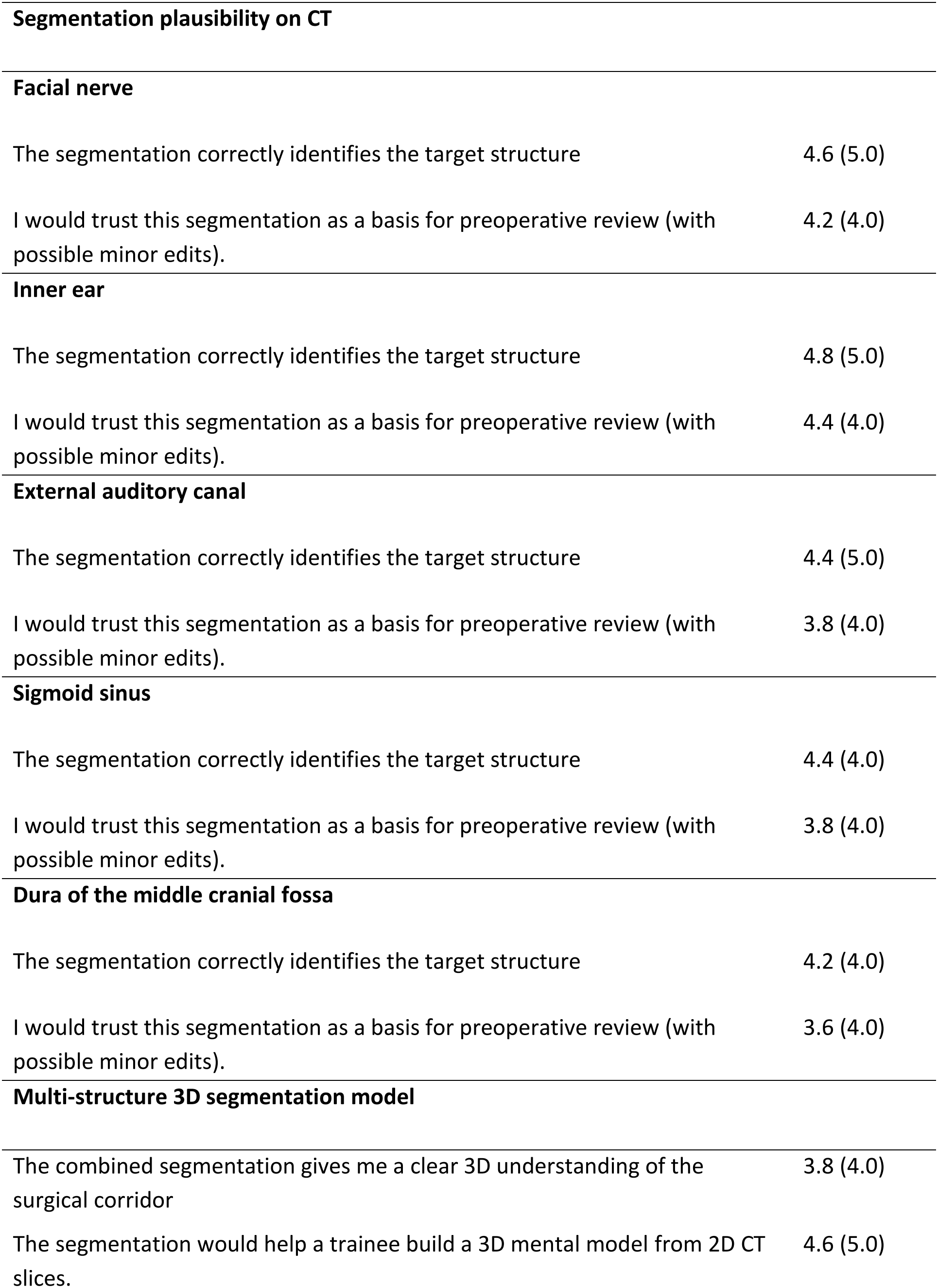
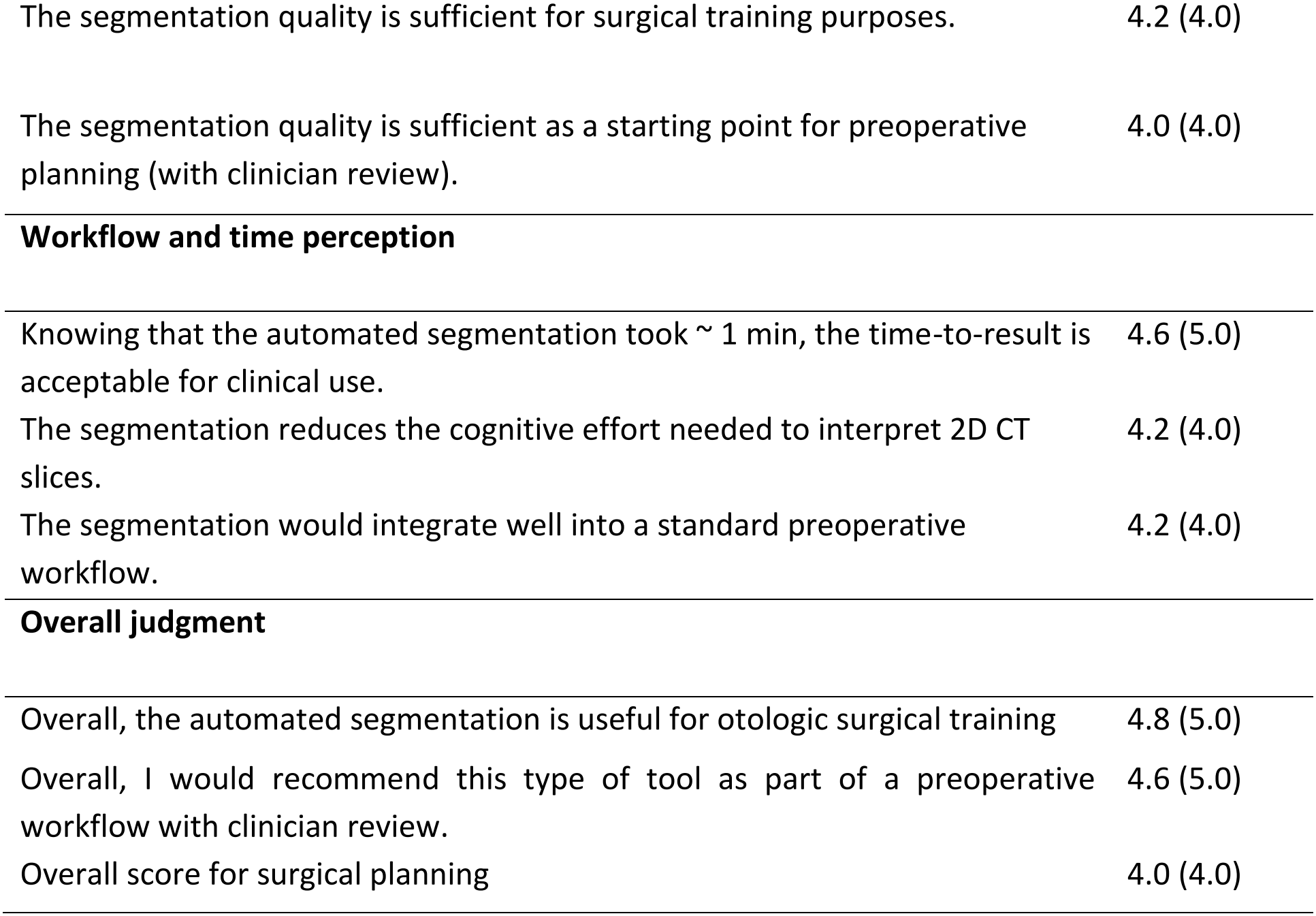
Surgeon-assessed anatomical correctness and usability of automated segmentations for preoperative planning and otologic surgical training in a simulated setting. Five ENT specialists rated each item using a five-point Likert scale: 1 (strongly disagree/not usable), 2 (disagree / major revisions needed), 3 (neutral / minor revisions needed), 4 (agree / minor edits acceptable), and 5 (strongly agree/ready to use without modification). Results are presented as mean (median).

## DISCUSSION

In this study, we developed and evaluated an nnU-Net-based model for simultaneous multi-class segmentation of five anatomical temporal bone structures relevant to otologic surgery, particularly procedures involving the mastoid region. The model achieved high segmentation accuracy in the development dataset (mean Dice 0.77–0.94 across the five anatomical structures) and generalized to independent datasets acquired using imaging systems and acquisition protocols not represented during training. On conventional CT, a modality not included in training, segmentation performance for the inner ear and external auditory canal was maintained at the level of internal validation. In addition to well-defined anatomical structures, such as the inner ear and external auditory canal, the model also segmented more challenging structures, including the facial nerve, sigmoid sinus, and dura, although with lower accuracy in the independent test set. Despite the more demanding imaging conditions encountered in the independent test datasets (conventional CT and CBCT with higher image noise), the model generally retained its ability to produce anatomically plausible segmentations. Surgeon assessments further indicated that the generated segmentations and derived 3-D visualizations were considered useful for otologic surgical training and clinician-reviewed preoperative planning. These findings suggest that automated segmentation is feasible and may serve as a foundation for computer-assisted surgical planning and education tools.

Previous studies on automated temporal bone segmentation have demonstrated promising results, particularly for well-defined structures such as the inner ear (cochlea, vestibule and semicircular canals) or cochlea, where Dice values above 0.90 have frequently been reported [4, 9–12, 14–17, 20–23]. In contrast, segmentation of smaller or less clearly visualized structures, including the facial nerve, sigmoid sinus, and dura, remains more challenging and shows greater variability between studies [4, 7, 12, 14, 16, 17, 20, 22, 23]. In the present study, internal validation Dice values for the facial nerve (0.85) and external auditory canal (0.91) were at the upper end of previously reported ranges. However, direct comparison is difficult because many studies evaluated performance using only (internal) validation results [7, 10, 17, 23] or evaluated their models using test data originating from the same source population as the training data [4, 9, 11, 12, 14–16, 19–22]. Although such evaluations are useful for model development, they may overestimate generalizability to new imaging systems, conditions or institutions [24, 25].

Only a limited number of previous studies have evaluated temporal bone segmentation models using fully independent datasets [13, 18]. These studies focused on inner ear segmentation and reported test Dice values of 0.83 (MRI) and 0.86 (CT) for the inner ear or cochlea [13, 18]. Our model achieved a mean Dice of 0.90 for the inner ear on the pooled independent test data (*Somatom* and *Accuitomo*, n = 11) and 0.94 on the conventional CT data alone (*Somatom*, n = 5), which is comparable to or higher than the values reported in these studies, although direct comparison is limited by differences in datasets, imaging modalities, and label definitions. To our knowledge, this is the first study to extend independent testing to several other surgically relevant temporal bone structures: facial nerve (pooled mean Dice = 0.65), external auditory canal (0.80), sigmoid sinus (0.60), and dura of the middle cranial fossa (0.57). Performance for these structures could likely be improved with larger and more diverse training data, although manual segmentation of additional datasets is laborious.

The independent test datasets differed substantially from the training data, providing a demanding assessment of model generalizability. The *Accuitomo* dataset [26] had a broader intensity range and more image noise, whereas our in-house *Somatom* dataset was acquired using conventional high-resolution CT rather than cone-beam CT. On the *Somatom* dataset, performance for the inner ear and external auditory canal was close to internal validation, indicating that the change in imaging modality alone had a limited effect on these structures. The largest decreases in performance were observed in the *Accuitomo* dataset, likely because its noise levels were not represented during training. Despite these differences, the model produced anatomically plausible segmentations across both independent datasets. These findings indicate that the model’s segmentation capabilities were not restricted to the specific imaging conditions encountered during training and provide preliminary evidence of cross-scanner and cross-modality generalizability within the evaluated datasets. Although segmentation performance was lower overall in the independent test cohort than during validation (Figure 3), the independent testing results provide valuable evidence of both the model’s generalization capabilities and the challenges associated with transferring automated segmentation models to previously unseen imaging environments. The observed performance differences further reinforce the importance of independent testing as a complement to conventional cross-validation.

A strength of this study was the inclusion of a clinical usability assessment investigating the potential relevance of automated segmentation in a surgical context. Surgeons rated the segmentations highly for otologic surgical training (mean 4.8) and would recommend this type of tool as part of a clinician-reviewed preoperative workflow (mean 4.6). The approximately one-minute processing time on a standard laptop was also considered acceptable for clinical use (mean 4.6). Trust in the segmentations as a basis for preoperative review was lower for the dura, sigmoid sinus, and external auditory canal (means 3.6–3.8). For the dura and sigmoid sinus, this is consistent with the lower quantitative performance, whereas for the external auditory canal, it suggests that volumetric overlap metrics do not fully capture surgeons’ requirements. Importantly, these findings complement the quantitative segmentation results by indicating that the generated outputs were perceived as useful by their intended clinical users. However, the usability assessment was conducted using ex vivo specimens in a simulated surgical planning setting rather than in actual clinical practice. Therefore, these findings provide preliminary evidence of perceived clinical usefulness rather than direct evidence of clinical utility in real-world surgical workflows. Nevertheless, the findings suggest that segmentation accuracy metrics alone may be insufficient to determine clinical usefulness, which also depends on anatomical plausibility, interpretability, speed, and compatibility with clinical workflows. By combining quantitative performance evaluation with a surgeon-based assessment, the present study provides a more comprehensive perspective on the potential practical value of automated temporal bone segmentation.

We provide an openly available segmentation label dataset comprising 48 temporal bone CT scans from two existing open-access datasets: Accuitomo [26] (n = 6) and DynaCT [15] (n = 42). The segmentation labels made available under a Creative Commons Attribution 4.0 International (CC BY 4.0) license [33], extend the research value of the original imaging datasets and provide a resource for future model development, independent evaluation, and comparative studies.

This study has several limitations. First, the model was developed and evaluated using ex vivo temporal bone specimens without pathological changes. Ex vivo data may not fully reflect the complexity of clinical imaging, including differences in soft tissue characteristics, vascular structures, anatomical variability, pathological changes, and imaging artifacts. Therefore, the model must be retrained and validated using in vivo clinical datasets before clinical use.

Second, the sample size was limited, particularly in the independent test set, which comprised only 11 specimens (five conventional CT and six CBCT scans). Given the high inter-individual variability of temporal bone anatomy, this sample is unlikely to capture the full range of anatomical variation, and the independent test results should be interpreted with caution. Furthermore, the development dataset was acquired using only three CBCT systems, and the performance difference between cross-validation and independent testing indicates sensitivity to previously unseen imaging characteristics. Larger and more heterogeneous multi-center datasets are needed to improve and confirm generalizability.

Third, the statistical analysis was descriptive. No formal statistical comparisons were performed between internal validation and independent testing or between test datasets. In addition, the evaluation metrics have structure-dependent limitations. Dice is sensitive to the size and shape of the segmented structure, and because the sigmoid sinus and dura were segmented as one- to three-voxel-thick interfaces, small boundary displacements may substantially reduce Dice values. Metric values are therefore not directly comparable between structures or with previous studies using different label definitions.

Fourth, manual reference segmentations are inherently associated with inter-annotator variability, even when performed by experienced experts. Small differences in the delineation of anatomical boundaries may occur between annotators and influence both the reference standard and the resulting evaluation metrics. In this study, the ground truth segmentations were based on consensus annotations from only two experts, and inter-annotator variability was not quantified. Future studies could incorporate a larger number of independent expert annotations and consensus-based reference standards to better account for inter-annotator differences and improve evaluation reliability.

Fifth, the clinical usability assessment was limited in scope. Five surgeons from a single institution evaluated three segmentations with near-median performance, which do not represent the poorest model outputs, and inter-rater agreement was not assessed. The assessment was conducted in a simulated setting and reflects perceived usefulness rather than clinical utility. Taken together, these limitations indicate that the findings of this study should be considered preliminary.

Building on the promising segmentation performance, cross-scanner generalizability, and positive surgeon assessments observed in this study, future work should focus on developing and validating the model using larger, heterogeneous multi-center in vivo clinical cohorts. Integration of the segmentation pipeline into practical temporal bone surgery workflows, including streamlined 3-D visualization and prospective evaluation during surgical planning and training, will also be necessary to determine its clinical utility. In the meantime, the model may already have applications in cochlear implantation training, for example by enabling residents to perform preoperative planning prior to drilling practice.

In conclusion, we developed and evaluated an nnU-Net-based model for automated segmentation of surgically relevant temporal bone structures from CT imaging. The model achieved high segmentation accuracy for the inner ear and external auditory canal and produced anatomically plausible segmentations across independent datasets acquired using imaging systems not represented in the training data, including both cone-beam CT and conventional high-resolution CT scanners. On conventional CT, performance for the inner ear and external auditory canal was maintained at the level of internal validation, whereas performance decreased in the noisier CBCT test data. Although quantitative segmentation performance was lower for anatomically challenging structures such as the facial nerve, sigmoid sinus, and dura, the resulting segmentations and 3-D visualizations were positively evaluated by surgeons for their potential usefulness in otologic surgical training and clinician-reviewed preoperative planning. Furthermore, the openly available segmentation labels for CBCT scans provide a valuable resource for future model development, comparative evaluation, and reproducible research. These findings suggest that automated temporal bone segmentation is feasible and may serve as a foundation for future computer-assisted planning tools, while further validation in larger and more diverse in vivo clinical cohorts is required before routine clinical implementation.

## Data Availability

The original imaging data for the Accuitomo and DynaCT datasets are openly available through Zenodo at https://doi.org/10.5281/zenodo.1342657 and https://doi.org/10.5281/zenodo.8277158, respectively. The segmentation labels generated or refined for these datasets in the present study are openly available through the Finnish Fairdata services under a CC BY 4.0 license at https://doi.org/10.23729/fd-1e208300-7723-3d95-95c6-90f329fe9689. The data related to the ProMax, XFI, and Somatom datasets may be available from the corresponding author upon reasonable request and subject to ethical approval.

https://doi.org/10.5281/zenodo.1342657

https://doi.org/10.5281/zenodo.8277158

## Acknowledgements

The authors wish to acknowledge CSC – IT Center for Science, Finland, for generous computational resources.

## Use of Artificial Intelligence

During the preparation of this manuscript, the authors used Microsoft Copilot to improve the readability and language of the text and to assist in translating selected passages. The authors reviewed and edited the output as necessary and take full responsibility for the final content of the publication.

## Author contributions

***Conceptualization:*** Järvenpää, Iso-Mustajärvi, Tanska *-**Methodology:*** All authors – ***Software:*** Järvenpää – ***Formal Analysis:*** Järvenpää – ***Investigation:*** Järvenpää – ***Data curation:*** Järvenpää, Iso-Mustajärvi – ***Visualization:*** Järvenpää – ***Writing - Original Draft:*** Järvenpää – ***Writing - Review & Editing:*** All authors – ***Resources*:** Iso-Mustajärvi, Timonen, Tanska – ***Supervision:*** Tohka, Iso-Mustajärvi, Tanska – ***Funding Acquisition:*** Järvenpää, Timonen, Iso-Mustajärvi, Tanska.

## Funding Sources

The State Research Funding of university-level health research, Kuopio University Hospital, Wellbeing Services County of North Savo (grants 5551894 [MIM], 5203080 [PT], 5551894 [TT]), the Finnish ORL-HNS Foundation [JJJ, MIM], the Research Council of Finland (grants 354916 [PT], 358944 [JT, Flagship of Advanced Mathematics for Sensing Imaging and Modelling]), the Finnish Medical Foundation [MIM], Suomen korvakirurgiyhdistys [MIM].

## Role of the Funding Sources

The funding sources had no role in the study design, collection, analysis, or interpretation of data; in the writing of the manuscript; or in the decision to submit the manuscript for publication.

## Conflict of Interest Statement

The authors declare that they have no conflict of interest.

## Clinical trial number

Clinical trial number: not applicable.

## Data availability statement

The original imaging data for the *Accuitomo* and *DynaCT* datasets are publicly available through Zenodo at https://doi.org/10.5281/zenodo.1342657 and https://doi.org/10.5281/zenodo.8277158, respectively. The corresponding segmentation labels generated or refined in this study are openly available through the Finnish Fairdata research data services under the Creative Commons Attribution 4.0 International (CC BY 4.0) license: *Manual Segmentation Labels of Five Anatomical Temporal Bone Structures in Open-Access Cone-Beam CT Datasets* (https://doi.org/10.23729/fd-1e208300-7723-3d95-95c6-90f329fe9689). The data related to *ProMax*, *XFI* and *Somatom* datasets may be available from the corresponding author upon reasonable request and subject to ethical approval.

## Supplementary Material

### Section A

**Supplementary Table 1:** Overview of recent deep learning-based approaches for temporal bone segmentation, including network architectures, multi- or singe-class segmentation task, performance reported performance metrics; Dice Similarity Coefficient (Dice) and surface metrics; Hausdorff distance (HD), Average Hausdorff distance (AHD), 95th percentile Hausdorff distance (HD95), modified Hausdorff distance (mHD), ASSD = Average Symmetric Surface Distance), imaging modality, sample type, dataset splits (N_train & val_, N_test_, N_scanners_), performance reporting type (validation or testing result) and test set type if testing was used; hold-out test set or independent test set (fully independent testing studies bolded). Details; - = not reported, * = hold-out cohort: 5 ex-vivo specimen + 10 in-vivo specimen and independent cohort: 47 specimen from 3 open access datasets, ** = 70 µCT ex-vivo specimen + 70 CT in-vivo specimen, *** = hold-out test cohort: 8 µCT ex-vivo specimen + 8 CT in-vivo specimen and independent cohort: 2 CBCT specimen.

| **Study** | **Architecture** | **Structures** | **Inner ear** |  |  | **Facial nerve** |  |  | **Imaging modality** | **Sample type** | **Splits** | **Performance reporting** |  | **Test set type** |  |
|  |  |  | **Dice** | **AHD (mm)** | **ASSD (mm)** | **Dice** | **AHD (mm)** | **ASSD (mm)** |  |  |  | **Validation** | **Testing** | **Hold-out** | **Independent** |
|---|---|---|---|---|---|---|---|---|---|---|---|---|---|---|---|
| Hussain et al. 2021 [10] | AutoCasNet | Inner ear | 0.90 | 0.74 | - | - | - | - | µCT | ex-vivo | (17, 0, 1) | x |  |  |  |
| Lv et al. 2021 [17] | W-Net | Multi-class | 0.90 | - | 0.07 | 0.77 | - | 0.15 | CT | in-vivo | (30, 0, 1) | x |  |  |  |
| Ding et al. 2023 [23] | nnU-Net | Multi-class | 0.95 | 0.04 HD95 | - | 0.86 | 0.14 HD95 | - | CBCT | in-vivo | (15, 0, 1) | x |  |  |  |
| Fauser et al. 2019 [7] | 2D U-Net | Multi-class | 0.85 | - | - | 0.63 | - | - | CT | in-vivo | (24, 0, 1) | x |  |  |  |
| Li et al. 2022 [11] | LabyrinthNet | Inner ear | 0.96 | - | - | - | - | - | CT | in-vivo | (121, 38, 1) |  | x | x |  |
| Heutink et al. 2020 [9] | 2D ResNet | Cochlea | 0.90 | 0.32 | - | - | - | - | UHR-CT | in-vivo | (48, 75, 1) |  | x | x |  |
| Li et al. 2023 [21] | UNETR | Cochlea | 0.92 | - | - | - | - | - | CT | in-vivo | (77, 15, 2) |  | x | x |  |
| Wang et al. 2021 [14] | W-Net | Multi-class | 0.91 | 0.08 | - | 0.70 | 0.25 | - | CT | in-vivo | (30, 20, 1) |  | x | x |  |
| Neves et al. 2021 [4] | AH Net | Multi-class | 0.91 | 0.24 | - | 0.75 | 0.19 | - | CT | in-vivo | (125, 25, 1) |  | x | x |  |
| Ke et al. 2023 [12] | W-Net | Multi-class | 0.91 | - | 0.09 | 0.75 | - | 0.24 | CT | in-vivo | (60, 20, 1) |  | x | x |  |
| Neves et al. 2024 [20] | SwinUNETR | Multi-class | 0.95 | 0.32 HD95 | - | 0.86 | 0.46 HD95 | - | CT | in-vivo | (260, 65, -) |  | x | x |  |
| Zhang et al. 2026 [19] | MSFF-UNet | Multi-class | 0.87 | 0.15 | 0.09 | - | - | - | CT | in-vivo | (105, 15, 3) |  | x | x |  |
| Zhou & Li 2023 [22] | UNETR | Multi-class | 0.93 | 0.06 HD95 | - | 0.68 | 0.43 HD95 | - | CT | in-vivo | (118, 29, 3) |  | x | x |  |
| Nikan et al. 2021 [16] | PWD-3DNet | Multi-class | 0.90 | 0.27 mHD | - | 0.74 | 1.23 mHD | - | µCT, CT, CBCT | ex-vivo, in-vivo | (140**, 18***, 3) |  | x | x | x |
| Stebani et al. 2023 [15] | 3D Attention Unet | Inner ear | 0.92 | 0.21 | - | - | - | - | CT | ex-vivo, in-vivo | (38, 57*, 4) |  | x | x | x |
| Vaidyanathan et al. 2021 [13] | 3D U-Net | Inner ear | **0.86** | - | - | - | - | - | MRI | in-vivo | (1043, 177, 4) |  | x |  | **x** |
| Lim et al. 2024 [18] | 3D U-Net | Inner ear | **0.83** | - | - | - | - | - | CT | in-vivo | (271, 70, 5) |  | x |  | **x** |
| Our study | nnU-Net | Multi-class | **0.90** | **0.37 HD95** | **0.11** | **0.65** | **2.68 HD95** | **0.42** | CT | ex-vivo | (91, 11, 5) |  | x |  | **x** |

### Section B: Clinical usability assessment questionary

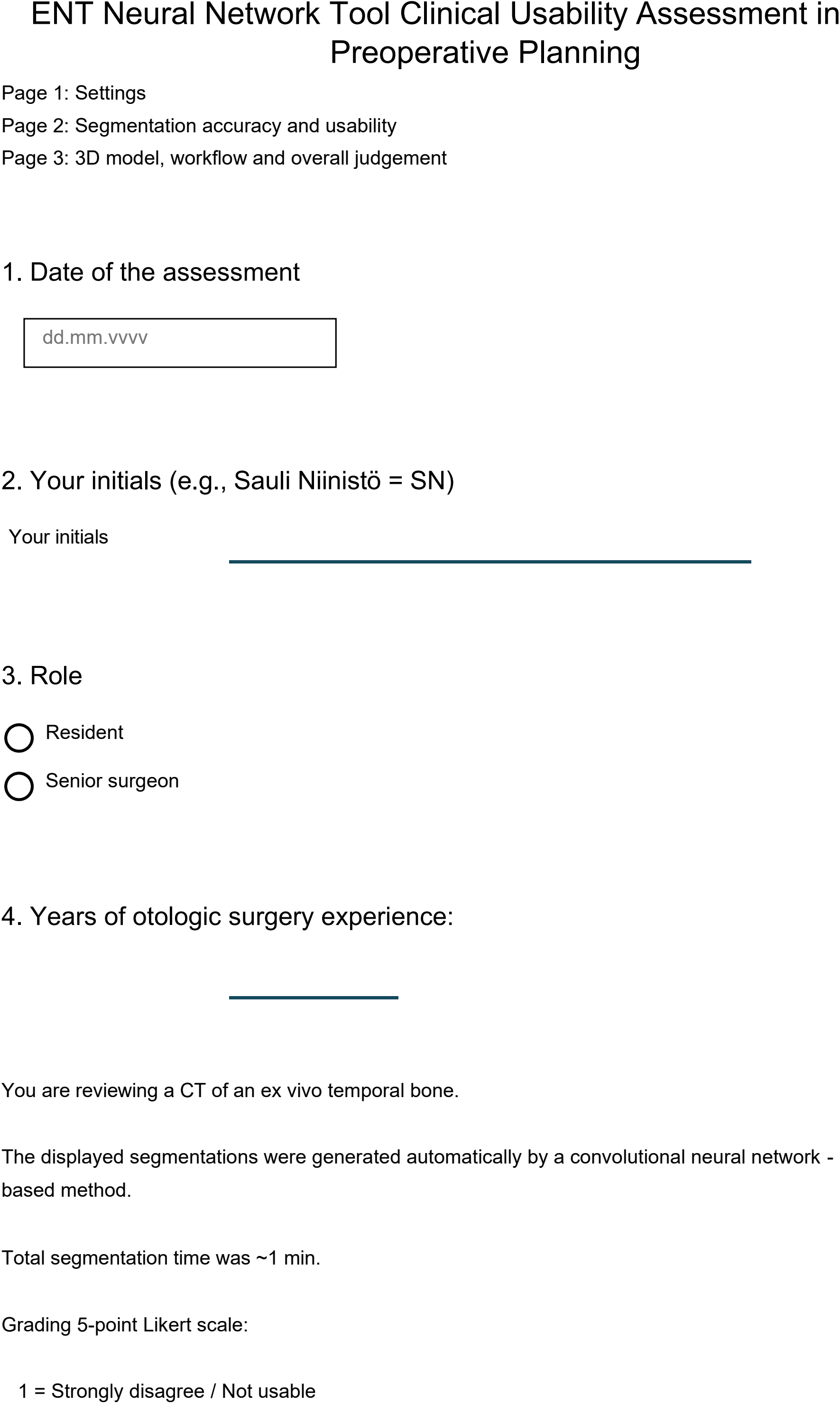
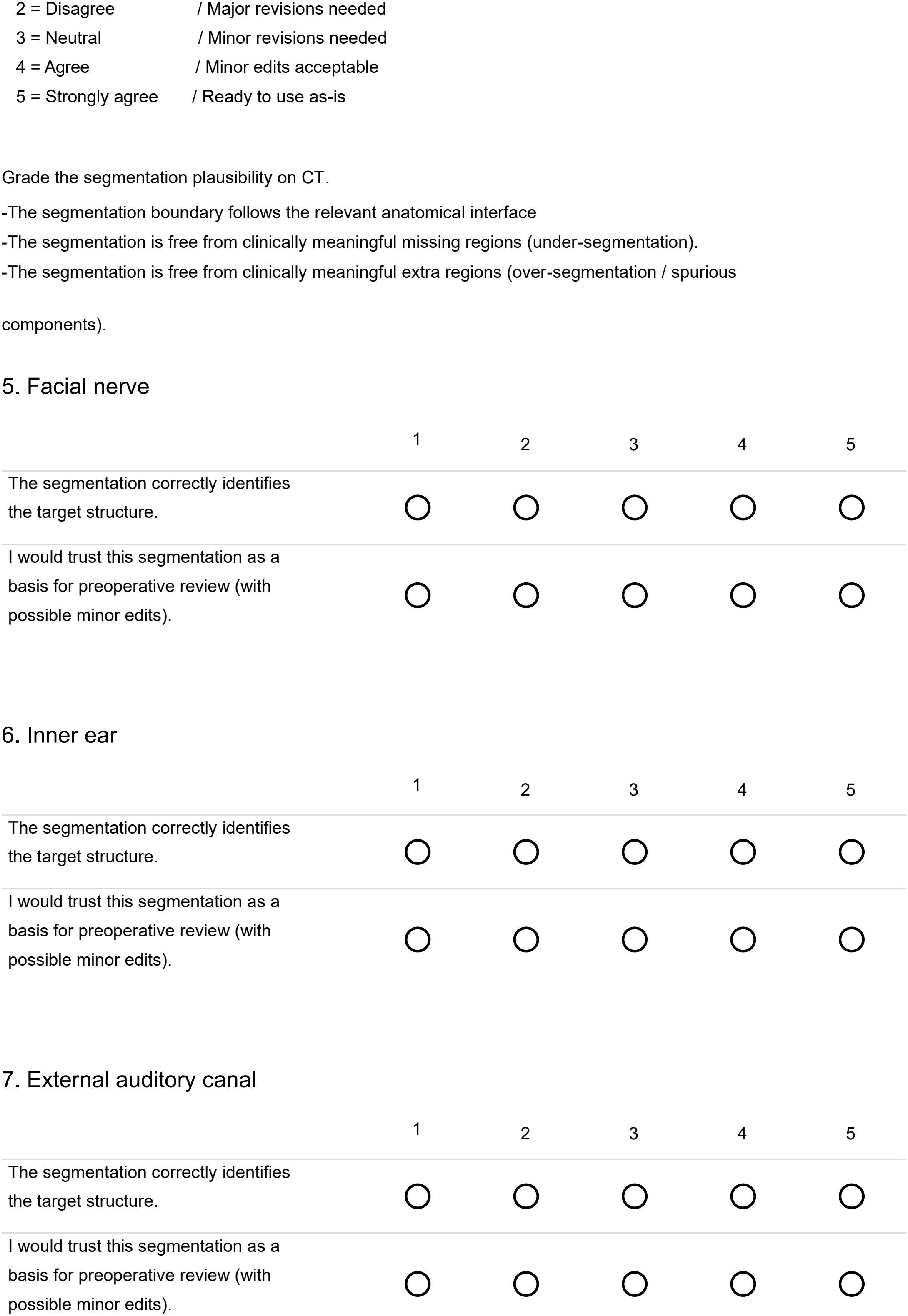
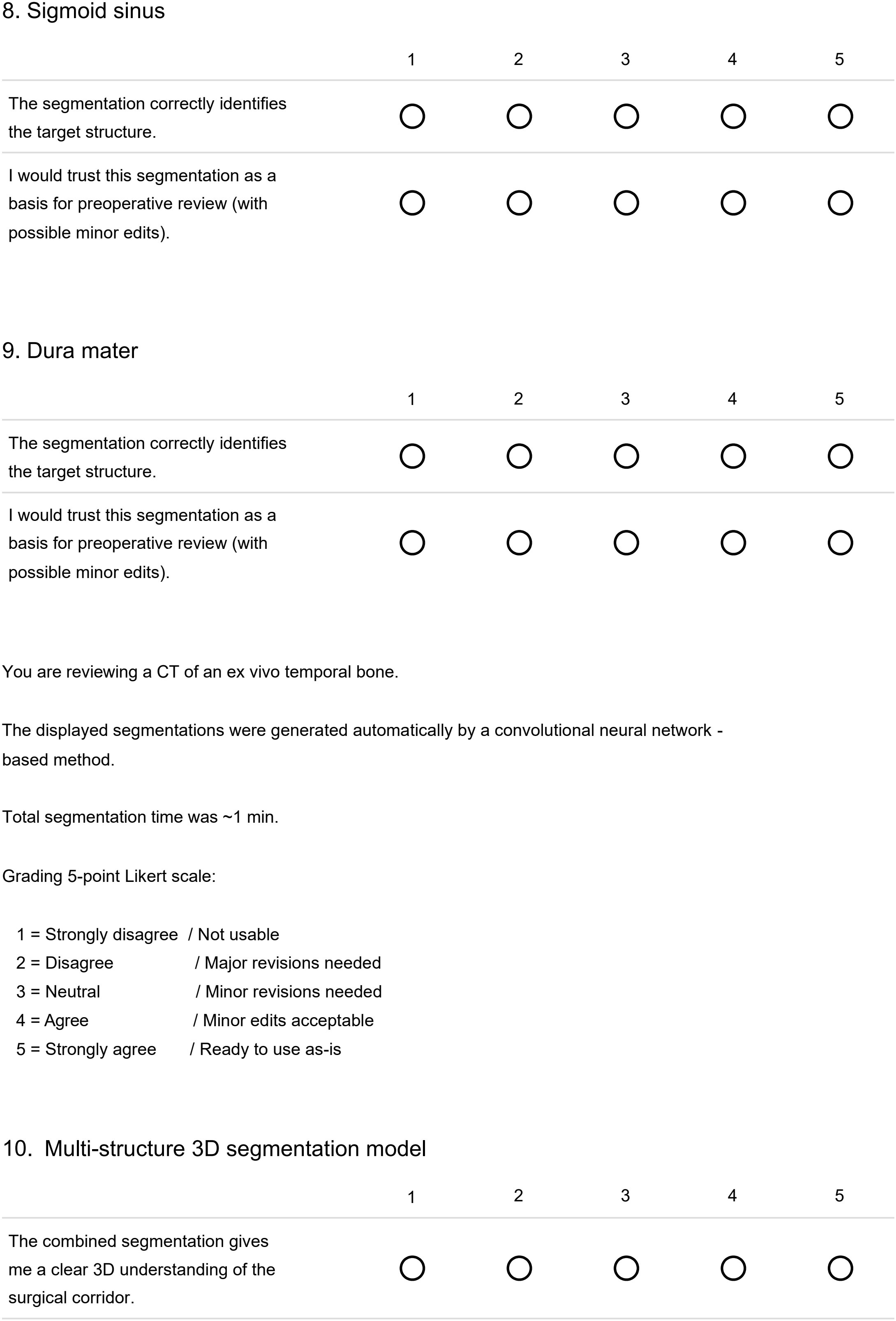
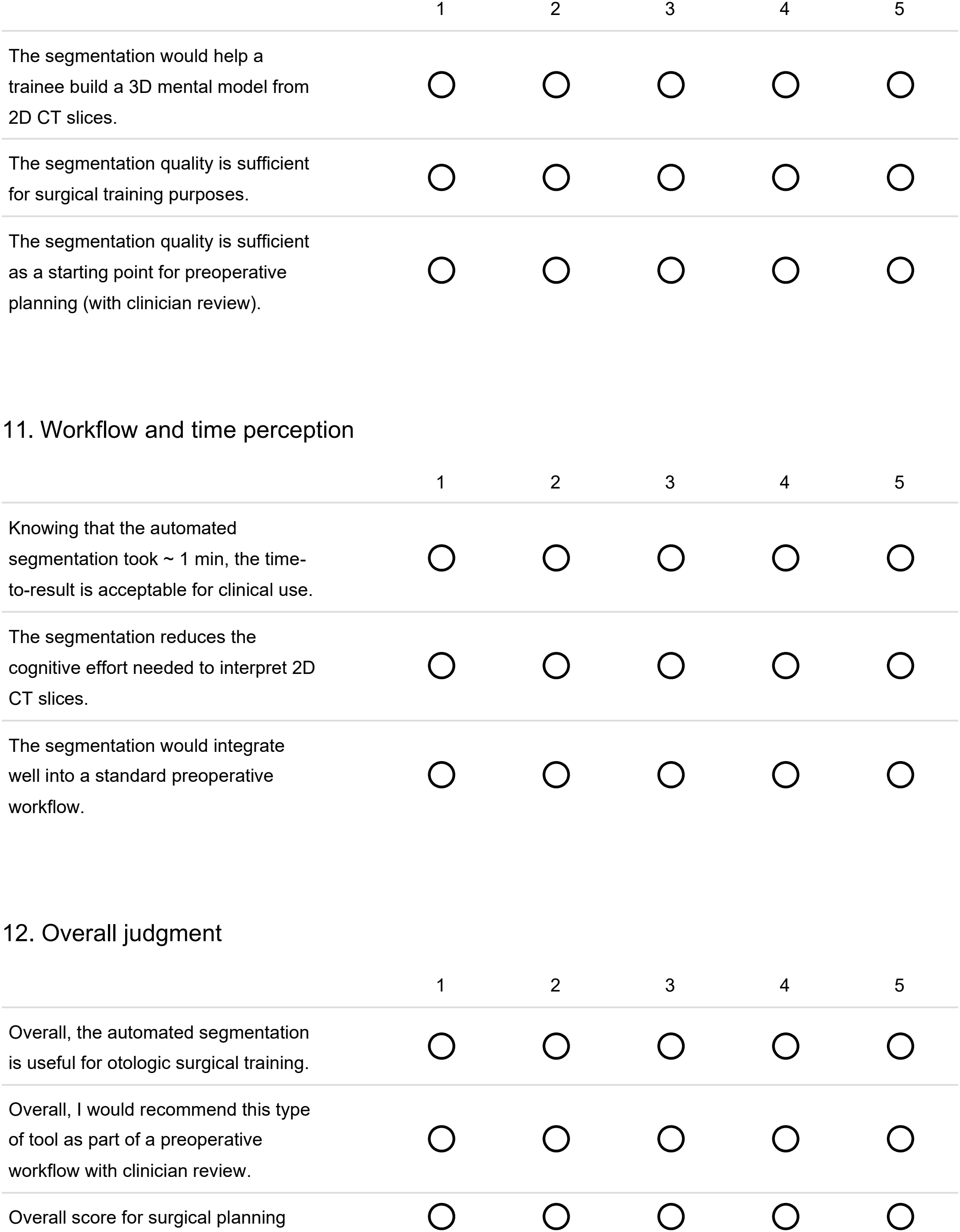

## Notes

### Competing Interest Statement

The authors have declared no competing interest.

### Author Declarations

The National Supervisory Authority for Welfare and Health (Valvira), Finland, gave approval for the use of the human cadaveric temporal bone specimens in this work (approval no. 9202/06.01.03.01/2013). The study also used two openly available, previously published datasets of human cadaveric temporal bones: OpenEar/Accuitomo (https://doi.org/10.5281/zenodo.1342657) and DynaCT (https://doi.org/10.5281/zenodo.8277158).

